# Vasomotor Symptoms and Alcohol Consumption During Midlife: Prospective Associations and Prediction of At-Risk Drinking

**DOI:** 10.64898/2026.12.15.26370584

**Authors:** Violet M. Kimble, Nina de Lacy

**Affiliations:** Department of Psychiatry, University of Utah, Salt Lake City, UT 84112; Huntsman Mental Health Institute, University of Utah Health Hospitals & Clinics, Salt Lake City, UT 84108

**Keywords:** alcohol consumption, machine learning, menopause transition, vasomotor symptoms, women’s health

## Abstract

Vasomotor symptoms and alcohol consumption may influence one another during midlife, yet their prospective associations and the predictive value of symptom history remain unclear. Here, we examined these associations in both directions and tested whether vasomotor symptom history improved prediction of subsequent at-risk drinking. We analyzed data from the baseline assessment through Visit 10 of the Study of Women’s Health Across the Nation (SWAN). Frequent vasomotor symptoms were defined as hot flashes, night sweats, or cold sweats on at least 6 of the preceding 14 days, and at-risk drinking as at least 8 estimated drinks per week. Pooled discrete-time models estimated associations with first observed onset over approximately one year. Among women consuming 1 to fewer than 8 drinks per week, cross-validation models tested whether VMS history improved prediction of at-risk drinking beyond current alcohol consumption and sociodemographic characteristics. The symptom-to-drinking analysis included 11,584 windows from 2,642 women and 169 events. Frequent vasomotor symptoms were associated with subsequent at-risk drinking (hazard ratio 1.70, 95% confidence interval 1.17– 2.47), although the estimate attenuated after further adjustment for smoking, body mass index, psychotropic medication, and hormone therapy (hazard ratio 1.43, 95% confidence interval 0.96– 2.13). The drinking-to-symptom analysis included 9,176 windows from 2,182 women and 867 events. Alcohol consumption was associated with subsequent frequent vasomotor symptoms (hazard ratio 1.13 per unit of ln[1 + drinks/week], 95% confidence interval 1.04–1.23). Adding symptom history increased AUROC from 0.768 to 0.785 for elastic net and from 0.775 to 0.786 for support vector machines, with no clear change in AUPRC. These findings support prospective associations in both directions, with the symptom-to-drinking association attenuated after additional adjustment. Symptom history offered modest gains in discrimination for subsequent at-risk drinking without clear improvement in precision-recall performance.

## 1. Introduction

Vasomotor symptoms (VMS), including hot flashes, night sweats, and cold sweats, are common during the menopause transition and can persist beyond the final menstrual period.^1,2^ More frequent symptoms are associated with sleep difficulty and poorer health-related quality of life.^3,4^ In the Study of Women’s Health Across the Nation (SWAN), hot flashes, night sweats, and cold sweats have been assessed together as a symptom cluster.^5^ Alcohol consumption also changes during midlife: US surveys documented increases in current drinking among women aged 45–64 between 2002 and 2012, and SWAN data show that women move both into and out of excessive drinking across menopausal stages.^6,7^ However, reviews have not found consistent evidence that the menopause transition itself increases alcohol consumption.^8^ Whether the symptoms experienced during midlife, rather than menopausal stage alone, precede changes in drinking remains open.

The relationship between VMS and alcohol consumption may operate in either direction. VMS have been associated with greater negative affect on the following day, and stress-related drinking provides a possible pathway from symptom burden to increased consumption.^9,10^ Conversely, among 2,394 premenopausal women, those who consumed 20–39 g of alcohol per day had a higher hazard of moderately to severely bothersome VMS than lifetime abstainers (HR 1.72, 95% CI 1.06–2.78).^11^ Higher alcohol consumption was also associated with more frequent VMS in a US cohort of people with and without HIV,^12^ and alcohol use is associated with estradiol concentrations, although findings vary by drinking pattern and reproductive context.^13^ Differences in symptom definitions, drinking measures, and study populations have made the existing evidence difficult to compare.^8^

Whether symptom history helps identify women who will subsequently develop at-risk drinking is a separate question. A risk factor can be associated with a later outcome without improving prediction beyond information already available at the index assessment.^14^ An association between current VMS and later drinking does not establish that repeated symptom measurements add information beyond current alcohol consumption and sociodemographic characteristics.

Using repeated SWAN assessments, we asked whether frequent VMS preceded the first observed report of at-risk drinking and whether higher alcohol consumption preceded the first observed report of frequent VMS, among women with no recorded history of the outcome. We then evaluated whether VMS history improved prediction of at-risk drinking among women consuming 1 to fewer than 8 drinks per week. We hypothesized that frequent VMS and higher alcohol consumption would each be associated with a higher subsequent hazard of the other outcome and that VMS history would improve discrimination beyond current drinking and sociodemographic characteristics. Six additional symptom domains were examined in secondary analyses.

## 2. Methods

### 2.1. Study design and data source

We analyzed de-identified public-use data from the SWAN, a multisite longitudinal cohort that enrolled 3,302 women aged 42–52 years in 1996–1997.^15^ Data included the cross-sectional Screener, baseline assessment, and Visits 1–10, obtained through the Inter-university Consortium for Political and Social Research (ICPSR).^16-27^ SWAN protocols were approved by institutional review boards at participating sites, and participants provided written informed consent. Under University of Utah IRB guidance for ICPSR public-use datasets, the analysis did not constitute human subjects research.

### 2.2. Alcohol consumption

Alcohol consumption was estimated from beer, wine, and liquor frequency items at Visits 1–4 and 6–10. The nine response categories were assigned values from 0.06 to 35 drinks per week (Table S3), which were summed across beverages without conversion to grams of ethanol. Women reporting no drinking since the preceding visit were assigned zero. When drinking was reported and at least one beverage response was available, missing beverage responses contributed zero. At-risk drinking was defined as at least 8 estimated drinks per week, the weekly component of the National Institute on Alcohol Abuse and Alcoholism definition of heavy drinking for women.^28^

### 2.3. Vasomotor symptoms and additional symptom domains

Hot flashes, night sweats, and cold sweats during the preceding two weeks were assessed as none, 1–5 days, 6–8 days, 9–13 days, or every day. Frequent VMS was defined as any of these symptoms occurring on at least 6 of 14 days, consistent with the three-symptom approach used in SWAN.^29^ The indicator was positive if any observed item met the threshold, negative if all observed items were below the threshold, and missing if all three items were missing. For prediction, VMS history was the mean and maximum of visit-level symptom scores before the index visit, including baseline. Six additional domains comprised 16 mood, sleep, urogenital, musculoskeletal, cognitive, and other somatic items, analyzed with prespecified binary thresholds (Table S3) for association and as item scores for prediction. Mood items were dichotomized at symptoms on at least 6 of the preceding 14 days, paralleling the VMS definition. Other domains followed SWAN symptom conventions: urogenital, musculoskeletal, cognitive, and other somatic symptoms on any day in the preceding two weeks; sleep difficulty at least three times per week; pain of moderate or greater severity in the preceding month; and tiredness most or all of the time. Because established clinical cutoffs are not available for most individual items, these thresholds were not intended as clinical case definitions.

### 2.4. Hormone measurements and covariates

Fasting serum estradiol (E2) and follicle-stimulating hormone (FSH) were assayed by the SWAN Central Laboratory at the University of Michigan using the ACS-180 platform, E2 in duplicate with a modified E2-6 immunoassay and FSH in singlicate with a two-site chemiluminometric immunoassay. Inter-assay and intra-assay coefficients of variation were 10.6% and 6.4% for E2 and 12.0% and 6.0% for FSH, respectively. Blood was drawn on days 2–5 of a spontaneous menstrual cycle when possible and otherwise as a random fasting sample. Hormone concentrations were natural-log transformed, with non-positive values treated as missing.^29^

Menopausal stage followed SWAN’s bleeding-based classification and was harmonized across visits as premenopause, early perimenopause, late perimenopause, postmenopause, surgical menopause, or indeterminate stage.^30^ Covariates included age, smoking, body mass index, current psychotropic medication use, current hormone therapy, household income, education, marital status, depressive symptoms, and difficulty falling asleep. Depressive symptoms were measured using the 20-item Center for Epidemiologic Studies Depression Scale and prorated when at least 16 items were answered.answered (Cronbach’s alpha = 0.90 across index visits).^31^

### 2.5. Analytic samples and outcome ascertainment

Analyses used person-visit index windows, each requiring an outcome assessment 0.5–1.5 years after the index visit. Events were identified at any assessment after index and up to 1.5 years later. Because missing earlier assessments were allowed, outcomes represent first observed rather than confirmed lifetime onset. Aim 1a examined frequent VMS at index and subsequent at-risk drinking, requiring fewer than 8 drinks per week at index and at every earlier observed alcohol assessment. Aim 1b examined index alcohol consumption and subsequent frequent VMS, requiring no frequent VMS at index or any earlier observed assessment. Women contributed successive eligible windows until onset. Women who did not develop the outcome were right-censored after their last eligible window because of loss to follow-up or the end of follow-up at Visit 10. Windows without an outcome assessment 0.5–1.5 years after index were excluded, but women could contribute later eligible windows. Estimates assume non-informative censoring conditional on covariates, which was examined using inverse-probability-of-follow-up weights. Aim 2 restricted the Aim 1a cohort to women consuming at least 1 but fewer than 8 drinks per week at index and predicted risk by the next approximately annual assessment.

### 2.6. Prospective association analyses

We fitted pooled discrete-time models with a complementary log-log link, treating each approximately annual window as one interval and using indicators for index visit to represent the baseline hazard. Hazard ratios (HRs) and 95% confidence intervals (CIs) were estimated using standard errors clustered by woman, and models used complete cases. The primary Aim 1a model adjusted for index visit, age, drinks per week at index, menopausal stage, ln E2, and ln FSH. The primary Aim 1b model included ln(1 + drinks per week) and adjusted for index visit, age, menopausal stage, ln E2, and ln FSH. Additional models added smoking, body mass index, psychotropic medication, and hormone therapy, and Aim 1b models also considered household income, education, depressive symptoms, and difficulty falling asleep. Estimates were not interpreted as causal effects.

### 2.7. Sensitivity and additional association analyses

Sensitivity analyses restricted the samples to natural menopause stages, excluded hormone therapy users or quality-flagged E2 measurements, and required complete responses to all three VMS items. To assess the influence of missing earlier visits, additional analyses required either a negative status at the immediately preceding comparable visit or an unbroken observed history. Stage-specific models compared premenopause and early perimenopause with late perimenopause and postmenopause; Wald tests assessed equality of exposure terms. Additional analyses examined individual VMS components, hormone concentrations, subthreshold symptoms, beverage type, nonlinearity, hormone therapy initiation, inverse-probability-of-follow-up weights, and six other symptom domains, with Benjamini–Hochberg correction for the domain analyses (Tables S1 and S4). E-values were calculated by treating HRs as approximate risk ratios.^32^

### 2.8. Incremental prediction analysis

Because VMS history is available to clinicians at little cost, we asked whether it adds information to what is already known about a woman’s drinking. We therefore compared nested predictor sets, so that any change in performance could be attributed to the added predictors. The reference predictor set (B0), which was not intended as a comprehensive clinical prediction model, contained current drinks per week, age, household income, an income-missing indicator, and four marital-status indicators. M0 added the historical mean and maximum VMS scores. M1–M6 successively added mood, sleep, urogenital, musculoskeletal, cognitive, and other somatic items, yielding a maximum of 26 candidate predictors. Because the sample contained 163 events, M1–M6 were considered exploratory.

We fitted three algorithms so that conclusions about incremental value would not depend on a single model class: elastic net logistic regression, XGBoost gradient-boosted trees, and radial-basis support vector machines.^33-35^ Models were evaluated using 10-fold cross-validation repeated five times. Folds were assigned by woman and stratified by event status, so that windows from the same woman never appeared in both training and test data. Hyperparameters were selected by nested cross-validation, with a grid search over woman-grouped inner folds (five for elastic net and XGBoost, three for support vector machines) that selected the configuration with the highest AUROC. For elastic net, the grid crossed the mixing parameter α (0, 0.25, 0.5, 0.75, 1) with a 50-value penalty path. For XGBoost, it crossed maximum tree depth (2, 3, 4) and learning rate (0.05, 0.1), with up to 200 boosting rounds chosen by early stopping and row and column subsampling of 0.8. For support vector machines, it crossed the cost parameter C (0.1, 1, 10) and kernel width γ (1/p, 0.01, 0.1, where p is the number of predictors), with classes weighted inversely to their frequency. Missing values were imputed with training-fold medians, and predictors were z-score standardized for elastic net and support vector machines. Preprocessing was fitted within each inner training fold and refitted on the full outer training fold. Support vector machine probabilities were obtained by Platt scaling of woman-grouped five-fold out-of-fold decision scores.

Performance measures included area under the receiver operating characteristic curve (AUROC), area under the precision-recall curve (AUPRC), Brier score, log loss, calibration intercept, and calibration slope. AUPRC used Davis–Goadrich interpolation.^36^ Metrics were calculated from out-of-fold predictions within each repeat and then averaged. Percentile 95% CIs were obtained from 1,000 woman-level bootstrap resamples without refitting. Performance across the cumulative symptom-domain sets is reported in Table S2.

### 2.9. Software and reproducibility

Analyses used R 4.6.1 with sandwich 3.1-3 and Python 3.9.6 with scikit-learn 1.6.1 and XGBoost 2.1.4.^37-39^ SWAN public-use data are available through ICPSR under its Terms of Use and are not redistributed with the code. The analysis code is available on GitHub: https://github.com/delacylab/vms-alcohol-repo.

## 3. Results

### 3.1. Participant selection and follow-up

Aim 1a included 12,647 eligible windows from 2,706 women and 179 events (Figure S1). The primary-model sample comprised 11,584 windows from 2,642 women and 169 events (1.5%). Frequent VMS was present in 2,315 windows (20.0%) contributed by 1,186 women, with 43 events. Aim 1b included 9,973 eligible windows from 2,245 women and 952 events. Its primary-model sample comprised 9,176 windows from 2,182 women and 867 events (9.4%).

The median interval from index to the last assessment within a window was 1.00 year (interquartile range 0.94–1.08), and follow-up was 0.75–1.25 years for 91.2% of Aim 1a windows and 91.3% of Aim 1b windows. No Aim 1a event occurred before 0.5 years; one Aim 1b event occurred at 0.35 years. Forty-one Aim 1a windows overlapped a preceding window, but each first onset was assigned to only one event window. The prediction sample included 3,095 windows from 1,070 women, with 163 events (5.3%). Mean age was 50.3 years in Aim 1a, 49.5 years in Aim 1b, and 50.2 years in Aim 2. Sample characteristics are reported in Table 1; comparisons of included and excluded windows are reported in Table S5. Excluded windows had fewer events than included windows in Aim 1a (0.9% vs 1.5%) and higher index alcohol consumption in Aim 1b (median 0.58 vs 0.18 drinks per week).

**Table 1.** Characteristics of the analytic samples. This table reports the descriptive statistics of the demographic characteristics and covariates in the analytic samples

| **Characteristic** | **Aim 1a<br>VMS to at-risk drinking** | **Aim 1b<br>Alcohol to VMS** | **Aim 2<br>Prediction** |
|---|---|---|---|
| **Index windows, n** | 11,584 | 9,176 | 3,095 |
| **Women, n** | 2,642 | 2,182 | 1,070 |
| **Outcome events, n (%)** | 169 (1.5) | 867 (9.4) | 163 (5.3) |
| **Age, years, mean (SD)** | 50.3 (3.9) | 49.5 (3.6) | 50.2 (3.9) |
| **Drinks/week, median (IQR)** | 0.2 (0.0–1.0) | 0.2 (0.0–1.5) | 3.1 (1.5–4.5) |
| Frequent VMS (≥ 6 of the past 14 days), % [n missing] | 20.0 [0] | 0.0 [0] | 19.9 [2] |
| **BMI, kg/m<sup>2</sup>, mean (SD) [n missing]** | 28.7 (7.3) [266] | 27.7 (7.0) [170] | 27.0 (6.1) [150] |
| CES-D ≥ 16, % [n missing] | 17.7 [76] | 14.1 [46] | 15.0 [34] |
| **Psychotropic medication, current, % [n missing]** | 15.0 [0] | 11.6 [0] | 16.9 [8] |
| **Hormone therapy, current, % [n missing]** | 11.9 [0] | 10.3 [0] | 13.8 [8] |
| **Menopausal stage [n missing]** | [0] | [0] | [11] |
| **Premenopausal, %** | 11.0 | 14.5 | 10.6 |
| **Early perimenopausal, %** | 42.7 | 51.4 | 43.0 |
| **Late perimenopausal, %** | 8.6 | 6.6 | 7.8 |
| **Postmenopausal, %** | 25.4 | 16.2 | 25.4 |
| **Surgical menopause, %** | 4.0 | 2.8 | 3.0 |
| **Indeterminate (HT use), %** | 8.4 | 8.4 | 10.1 |
| **Smoking [n missing]** | [1] | [2] | [1] |
| **Never, %** | 62.6 | 64.9 | 52.9 |
| **Former, %** | 25.8 | 24.9 | 34.0 |
| **Current, %** | 11.5 | 10.3 | 13.1 |
| **Education (screener) [n missing]** | [61] | [64] | [11] |
| **Less than high school, %** | 4.4 | 3.8 | 2.6 |
| **High school, %** | 16.0 | 13.9 | 10.7 |
| **Some college/technical, %** | 31.9 | 28.5 | 30.4 |
| **College degree, %** | 22.5 | 25.5 | 23.2 |
| **Postgraduate, %** | 25.2 | 28.3 | 33.2 |
| **Household income [n missing]** | [564] | [427] | [102] |
| **< \$20,000, %** | 9.4 | 7.4 | 5.5 |
| **\$20,000–49,999, %** | 28.2 | 27.3 | 24.1 |
| **\$50,000–99,999, %** | 32.3 | 35.1 | 32.1 |
| ≥ \$100,000, % | 30.2 | 30.3 | 38.3 |
| **Marital status [n missing]** | [9] | [4] | [11] |
| **Single/never married, %** | 12.5 | 13.0 | 11.1 |
| **Married/living as married, %** | 66.4 | 67.2 | 70.1 |
| **Separated, %** | 3.2 | 3.1 | 3.2 |
| **Widowed, %** | 3.2 | 2.5 | 2.5 |
| **Divorced, %** | 14.8 | 14.3 | 13.0 |

*Abbreviations:* BMI, body mass index; CES-D, Center for Epidemiologic Studies Depression Scale; IQR, interquartile range; SD, standard deviation; VMS, vasomotor symptoms.

### 3.2. Frequent vasomotor symptoms precede at-risk drinking with attenuation after additional adjustment

Frequent VMS was associated with a higher subsequent hazard of at-risk drinking in the primary model (HR 1.70, 95% CI 1.17–2.47; *p* = 0.005; Figure 1A). On the common complete-case sample used to compare adjustment steps, the primary specification yielded an HR of 1.65 (95% CI 1.12–2.42). The estimate attenuated to 1.46 (95% CI 0.99–2.15) after adding smoking, body mass index, and psychotropic medication and to 1.43 (95% CI 0.96–2.13) after further adjustment for hormone therapy (Table S1).

**Figure 1.**
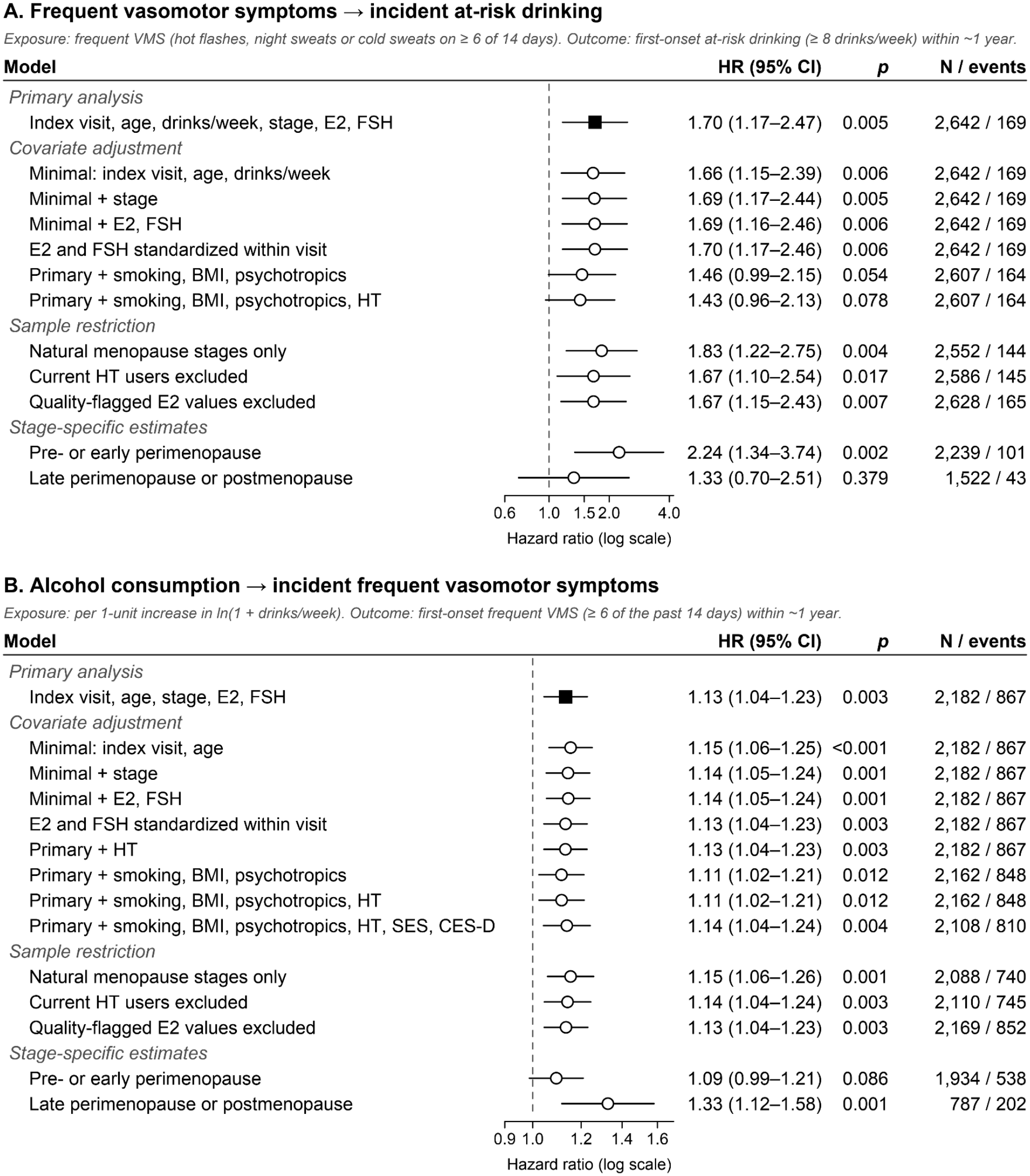
Prospective associations between vasomotor symptoms and alcohol consumption. Adjusted hazard ratios and 95% confidence intervals are from pooled discrete-time models with a complementary log-log link and standard errors clustered by woman. (A) Frequent vasomotor symptoms at index and first observed at-risk drinking (11,584 windows from 2,642 women; 169 events). (B) Index alcohol consumption and first observed frequent vasomotor symptoms (9,176 windows from 2,182 women; 867 events). Abbreviations: CI, confidence interval; HR, hazard ratio; VMS, vasomotor symptoms.

The association was similar when eligibility required a negative status at the immediately preceding comparable visit (HR 1.75, 95% CI 1.20–2.54; 10,829 windows, 167 events) or an unbroken observed history (HR 1.87, 95% CI 1.18–2.97; 7,919 windows, 107 events). Other sensitivity estimates ranged from 1.67 to 1.83. Stage-specific HRs were 2.24 (95% CI 1.34–3.74) in premenopause and early perimenopause and 1.33 (95% CI 0.70–2.51) in late perimenopause and postmenopause. The exposure terms did not differ statistically (*p* = 0.22).

Component HRs were 1.66 for hot flashes, 1.81 for night sweats, and 2.48 for cold sweats. At complete-item index visits, cold sweats overlapped with hot flashes or night sweats in 349 of 376 visits, and the 27 visits with cold sweats alone contained no events. E-values were 2.79 for the primary estimate and 1.61 for its lower confidence limit.

### 3.3. Alcohol consumption precedes frequent vasomotor symptoms

Higher index alcohol consumption was associated with first observed frequent VMS (HR 1.13 per unit of ln[1 + drinks/week], 95% CI 1.04–1.23; *p* = 0.003; Figure 1B). The fully adjusted estimate was 1.11 (95% CI 1.02–1.21). Estimated HRs comparing 1, 7, and 14 drinks per week with no drinking were 1.09, 1.29, and 1.40, respectively. The spline analysis did not show clear evidence of nonlinearity (*p* = 0.14).

Requiring a negative status at the immediately preceding comparable visit or an unbroken observed history yielded HRs of 1.14 (95% CI 1.05–1.23; 8,948 windows, 839 events) and 1.15 (95% CI 1.05–1.25; 8,568 windows, 798 events). Stage-specific HRs were 1.09 (95% CI 0.99– 1.21) in premenopause and early perimenopause and 1.33 (95% CI 1.12–1.58) in late perimenopause and postmenopause. The test comparing exposure terms did not meet the prespecified threshold (*p* = 0.057). Other sensitivity estimates were similar to the primary result (Table S1). Seven of the 867 VMS onsets were defined by cold sweats alone. E-values were 1.52 for the primary estimate and 1.26 for its lower confidence limit.

### 3.4. Additional symptom domains do not meet the multiple-testing threshold

None of the six additional symptom domains was associated with subsequent at-risk drinking after correction for multiple testing (all q ≥ 0.81). Alcohol consumption was nominally associated with first observed sleep symptoms (HR 1.09, 95% CI 1.00–1.18; *p* = 0.041), but the association did not meet the multiple-testing threshold (q = 0.25) and attenuated after adjustment for frequent VMS (Table S4).

### 3.5. Vasomotor symptom history adds modest discrimination for at-risk drinking

Reference-model AUROCs were 0.768 for elastic net, 0.761 for XGBoost, and 0.775 for support vector machines. Adding VMS history increased AUROC to 0.785, 0.768, and 0.786, respectively. Paired AUROC differences were 0.018 (95% CI 0.007–0.029) for elastic net, 0.007 (95% CI −0.005 to 0.019) for XGBoost, and 0.011 (95% CI 0.003–0.021) for support vector machines. Corresponding AUPRC differences were 0.015, −0.003, and 0.005; all 95% CIs included zero (Figure 2). Adding all other symptom items did not improve M6 over M0 in any algorithm (Table S2).

**Figure 2.**
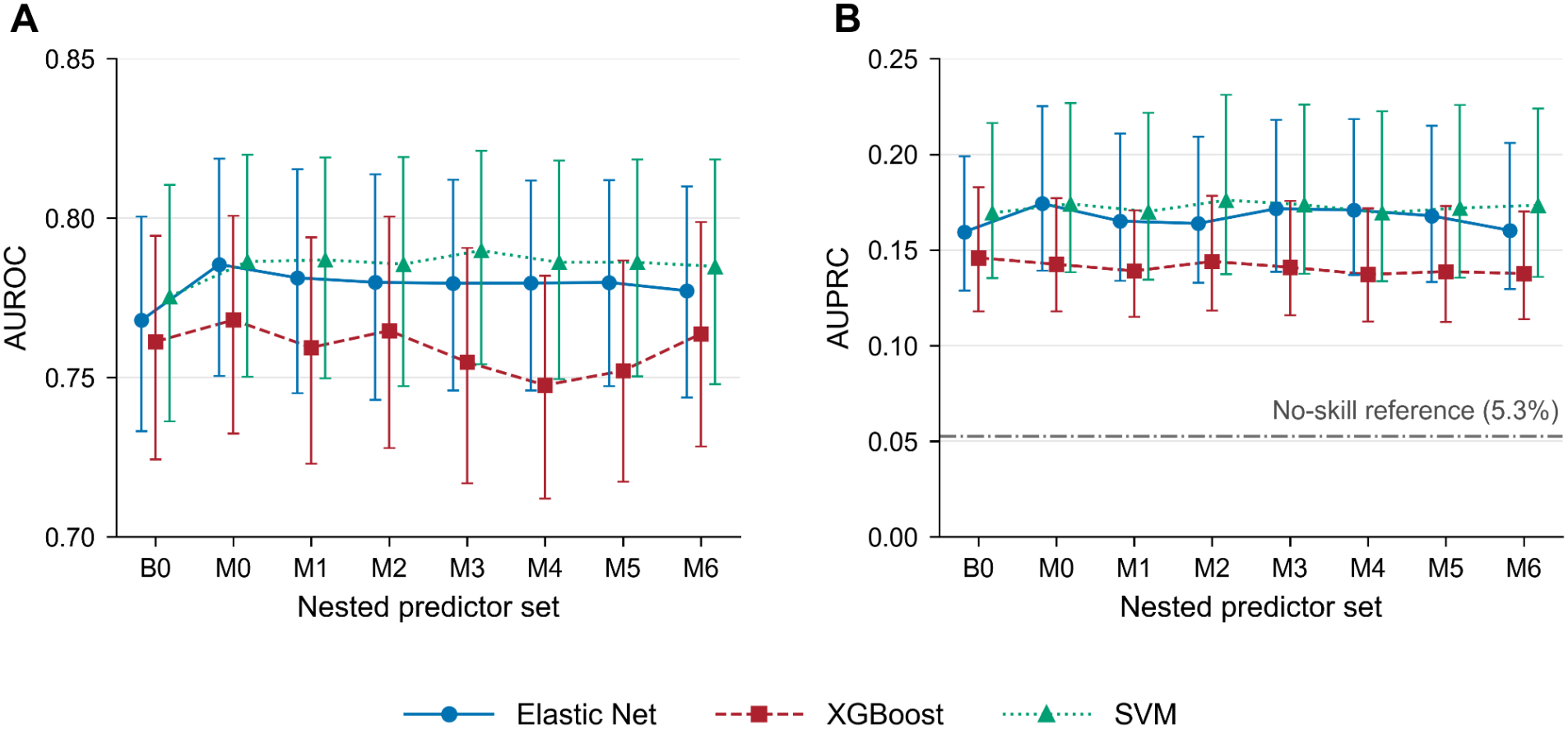
Incremental predictive performance after adding vasomotor symptom history. Points show paired differences between M0, which adds the historical mean and maximum vasomotor symptom scores, and the reference set B0, which contains current alcohol consumption and sociodemographic characteristics. Performance is expressed as the difference in area under the receiver operating characteristic curve or area under the precision-recall curve. Error bars indicate percentile 95% confidence intervals from woman-level bootstrap resampling. Sample: 3,095 index windows from 1,070 women; 163 events.

Elastic net and support vector machines produced mean predicted risks of 5.2%–5.3%, close to the observed event proportion of 5.3%. XGBoost produced mean risks of 6.2%–6.4%, indicating overprediction. Brier scores ranged from 0.0463 to 0.0480, and log loss ranged from 0.177 to 0.189. Discrimination and calibration results are reported in Table 2 and Figure 3.

**Table 2.** Internally evaluated discrimination and calibration for at-risk drinking prediction. B0, current drinks per week, age, household income, and marital status; M0, B0 plus the historical mean and maximum VMS scores; M6, M0 plus all other symptom items. Metrics are averaged over five repeats of woman-grouped 10-fold cross-validation, with percentile 95% CIs from 1,000 woman-level bootstrap resamples.

| Algorithm | **Predictor set** | **AUROC (95% CI)** | **AUPRC (95% CI)** | **Calibration intercept (95% CI)** | **Calibration slope (95% CI)** |
|---|---|---|---|---|---|
| **Elastic net** | B0 | 0.768 (0.733–0.801) | 0.159 (0.129–0.199) | −0.01<br>(−0.17, 0.14) | 1.18<br>(1.01–1.37) |
|  | M0 | 0.785 (0.751–0.819) | 0.174 (0.139–0.225) | 0.00<br>(−0.17, 0.14) | 1.13<br>(0.96–1.32) |
|  | M6 | 0.777 (0.744–0.810) | 0.160 (0.130–0.206) | −0.01<br>(−0.17, 0.14) | 1.20<br>(1.02–1.39) |
| **XGBoost** | B0 | 0.761 (0.724–0.795) | 0.146 (0.118–0.183) | −0.22<br>(−0.38, −0.07) | 1.14<br>(0.94–1.35) |
|  | M0 | 0.768 (0.732–0.801) | 0.142 (0.118–0.177) | −0.18<br>(−0.35, −0.03) | 1.09<br>(0.92–1.28) |
|  | M6 | 0.764 (0.728–0.799) | 0.138 (0.114–0.170) | −0.20<br>(−0.37, −0.05) | 1.08<br>(0.90–1.28) |
| **SVM** | B0 | 0.775 (0.736–0.810) | 0.169 (0.135–0.216) | 0.00<br>(−0.17, 0.15) | 0.97<br>(0.81–1.13) |
|  | M0 | 0.786 (0.750–0.820) | 0.174 (0.138–0.227) | 0.01<br>(−0.16, 0.16) | 0.96<br>(0.82–1.12) |
|  | M6 | 0.785 (0.748–0.818) | 0.173 (0.136–0.224) | 0.01<br>(−0.16, 0.15) | 0.98<br>(0.83–1.15) |

Abbreviations: AUPRC, area under the precision-recall curve; AUROC, area under the receiver operating characteristic curve; CI, confidence interval; SVM, support vector machine; VMS, vasomotor symptoms.

**Figure 3.**
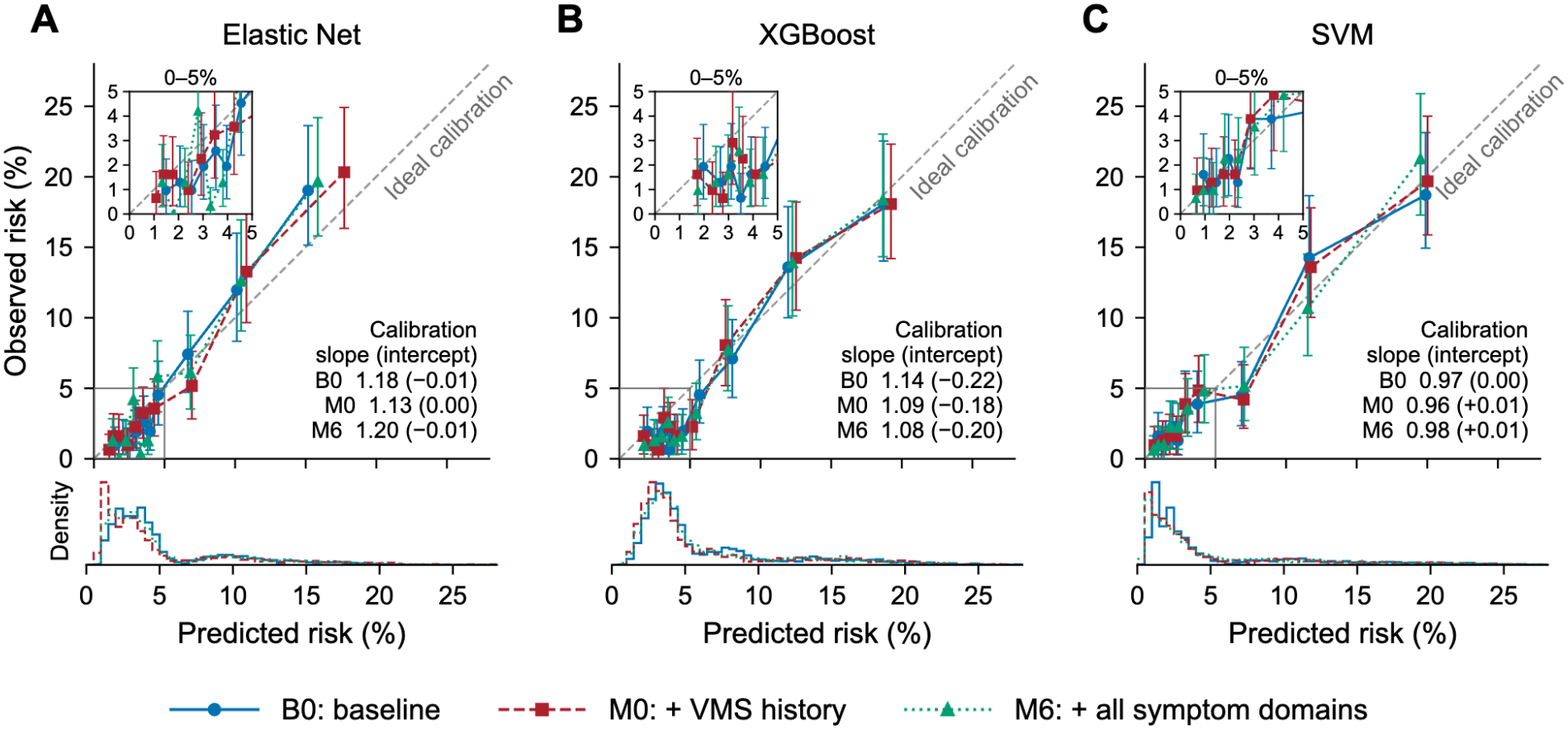
Calibration of internally evaluated prediction models. Repeat-averaged out-of-fold predicted risks were grouped into deciles. Points show observed event proportions with woman-level bootstrap 95% confidence intervals, and histograms show predicted-risk distributions. The diagonal denotes ideal calibration. Insets show predicted and observed risks from 0% to 5%. Sample: 3,095 index windows from 1,070 women; 163 events.

## 4. Discussion

VMS and alcohol consumption each preceded the other during midlife. Frequent VMS preceded first observed at-risk drinking, although this estimate attenuated after additional adjustment.

Higher alcohol consumption preceded first observed frequent VMS, with little change after broader adjustment. VMS history also added modest discrimination for subsequent at-risk drinking in elastic net and support vector machine models, but improvements in precision-recall performance remained uncertain. Women with frequent VMS were more likely to transition to at-risk drinking over the following year, and women with higher alcohol consumption were more likely to develop frequent VMS. Symptom history nonetheless contributed little to the prediction of at-risk drinking once current alcohol consumption was accounted for.

The associations concern symptom experiences within midlife and should not be interpreted as evidence that progression through menopause generally increases drinking. Reviews have found insufficient evidence that menopause itself consistently predicts heavier drinking or alcohol use disorder.^8,40,41^ Earlier SWAN studies found no adjusted baseline association between alcohol and VMS and no longitudinal association with symptom reporting.^29,42^ Our focus on first observed onset, with each risk set restricted to women without the relevant outcome, may contribute to these differences. Findings outside SWAN have also varied in direction across symptom definitions, alcohol measures, and populations.^11,43,44^

Coping-related drinking offers one possible explanation for the VMS-to-drinking association, but this pathway was not measured. Prospective and review evidence links stress and coping motives to later drinking, whereas a recent cross-sectional study found that overall menopausal symptom severity did not independently predict hazardous or harmful drinking.^10,45,46^ In the present study, the association attenuated after adjustment for smoking, body mass index, psychotropic medication, and hormone therapy within a common complete-case sample, but the analysis cannot distinguish confounding from adjustment for factors on relevant pathways. Symptom-related distress and reasons for drinking will need to be measured directly to evaluate a coping explanation.

Adjustment for E2, FSH, and menopausal stage did not establish that the associations were independent of endocrine processes. Relationships between alcohol and reproductive endocrine function vary with reproductive stage, drinking pattern, and exogenous hormone use,^13,47,48^ and studies using more frequent hormone measurements in younger women illustrate the value of within-person endocrine assessment but do not explain the present midlife associations.^49,50^ In female rats, ovarian hormone status can modify social behavior during cocaine abstinence through estradiol-sensitive L-type calcium channel mechanisms,^51^ and estradiol may shape responses to stress and social cues during abstinence.^52^ Repeated assessments during the menopausal transition could test whether women are more likely to drink after a distressing hot flash or night sweat and whether that association varies with estradiol levels within the same woman. Annual hormone concentrations may not capture the relevant variability, and the present analyses did not test mediation or a specific neuroendocrine mechanism.

VMS history added modest discrimination beyond current drinking and selected sociodemographic characteristics, with no clear AUPRC improvement. All three algorithms favored the model with VMS history, but the size of the gain differed: AUROC increased by 0.018 for elastic net, 0.011 for support vector machines, and 0.007 for XGBoost, and only the XGBoost interval included zero. Because the differences between algorithms were small relative to their confidence intervals and were not formally compared, we interpret this pattern as a small signal that was consistent in direction, not as evidence that one model class is better suited to these data. XGBoost may have gained least because VMS history entered as two continuous summary scores whose relationship with risk may be roughly graded. Penalized regression and kernel methods can use such a weak, smooth signal efficiently, whereas shallow trees fitted to 163 events split each predictor at a few thresholds and may need more events to recover it. XGBoost also had the lowest baseline AUROC and was the only algorithm that overpredicted risk. Taken together, the agreement in direction and the absence of AUPRC gains in every algorithm suggest that VMS history carries real but limited information beyond current drinking. That information is near the limit this sample can resolve, and it may refine risk ranking at the margin without clearly improving identification of the women who go on to at-risk drinking.

Similar AUROCs can coexist with differences in absolute risk calibration,^14,53^ and XGBoost modestly overpredicted risk (mean predicted 6.2%–6.4% vs observed 5.3%). Adding the remaining symptom items to M0 slightly lowered AUROC for elastic net (−0.008, 95% CI −0.019 to 0.002) and XGBoost (−0.004, 95% CI −0.014 to 0.006). From M3 onward, the available windows and events fell below the minimum sample size for the number of candidate predictors, so these small declines are consistent with the added items contributing more noise than signal.^54^ These analyses do not establish a clinical screening tool; external evaluation and assessment of decisions at relevant risk thresholds would be required before clinical use.

Strengths include separate outcome-free risk sets for each direction, sensitivity analyses addressing missing symptom history, hormone therapy, hormone measurement quality, and incomplete VMS responses, and woman-grouped cross-validation with preprocessing and tuning performed within the training folds. Nevertheless, the observational design, residual confounding, complete-case selection, and unavailable study site limit inference. Alcohol estimates were derived from frequency categories rather than standardized ethanol amounts or heavy-drinking occasions, and survey alcohol measures can contain systematic reporting error.^55^

Symptoms referred to the preceding two weeks at approximately annual visits, and exact follow-up duration was not modelled, although more than 91% of windows had 0.75–1.25 years of follow-up. Cold sweats may have causes other than menopausal VMS, although they rarely defined onset without hot flashes or night sweats in this study. Data collected in 1996–2008 may also differ from current drinking patterns and menopause care. National findings on high-risk drinking and alcohol use disorder provide broader context but concern different populations and outcomes.^56,57^ More recent cohorts that measure both VMS and alcohol use, such as the Australian Longitudinal Study on Women’s Health and Midlife in the United States, could test whether these associations hold among women reaching midlife today.

## 5. Conclusions

VMS and alcohol consumption were prospectively linked in both directions during midlife, although broader adjustment weakened the VMS-to-drinking association. Symptom history improved risk ranking for subsequent at-risk drinking only modestly; current consumption carried most of the predictive information. Alcohol use may be worth discussing with women experiencing frequent VMS, and VMS with women who drink. More frequent assessments of symptom-related distress, hormonal variability, and drinking motives would help clarify the processes underlying these associations.

## Data Availability

Data used in this study are publicly available through the Study of Women's Health Across the Nation (SWAN) public-use datasets archived at the Inter-university Consortium for Political and Social Research (ICPSR). This study used data from baseline through the tenth follow-up visit. Analysis code will be made available at https://github.com/delacylab/vms-alcohol-repo upon journal publication.

https://www.icpsr.umich.edu/web/ICPSR/series/253

https://www.swanstudy.org/swan-research/data-access/

## Acknowledgments

The Study of Women’s Health Across the Nation (SWAN) has grant support from the National Institutes of Health (NIH), DHHS, through the National Institute on Aging (NIA), the National Institute of Nursing Research (NINR), and the NIH Office of Research on Women’s Health (ORWH) (Grants U01NR004061; U01AG012505, U01AG012535, U01AG012531, U01AG012539, U01AG012546, U01AG012553, U01AG012554, U01AG012495). The content of this article is solely the responsibility of the authors and does not necessarily represent the official views of the NIA, NINR, ORWH, or the NIH.

