## Supplementary Material for "Vasomotor Symptoms and Alcohol Consumption During Midlife: Prospective Associations and Prediction of At-Risk Drinking"


### Contents


**Figure S1.** Sample selection for the association and prediction analyses.
**Table S1.** Association-model adjustment steps and sensitivity analyses.
**Table S2.** Prediction performance across cumulative symptom-domain sets.
**Table S3.** Alcohol response categories and symptom variable definitions.
**Table S4.** Associations involving additional symptom domains.
**Table S5.** Characteristics of included and excluded index windows.

**Figure S1.** Sample selection for the association and prediction analyses.

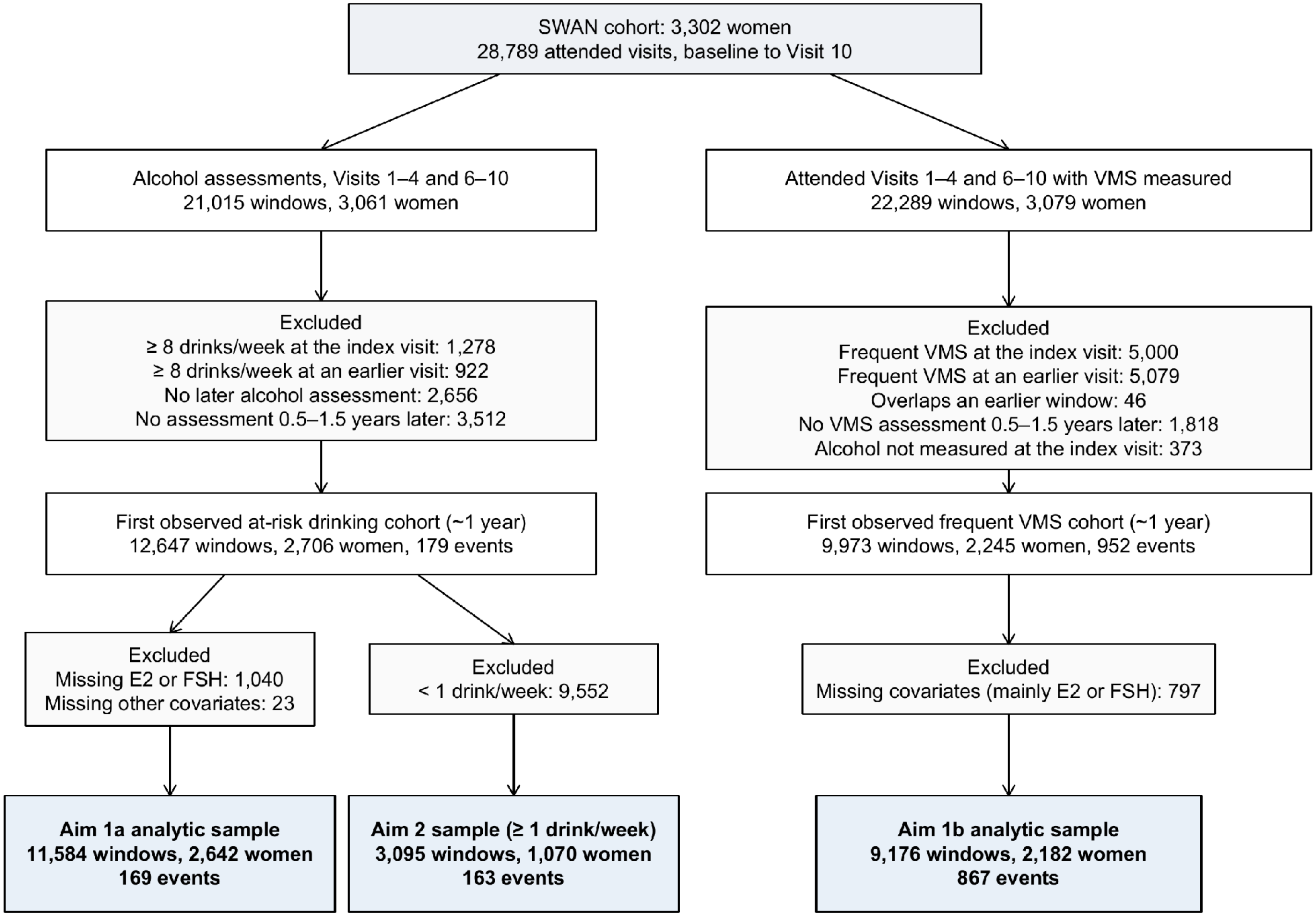



Windows: one index visit with its ~1-year follow-up; a woman can contribute several windows. Frequent VMS: hot flashes, night sweats or cold sweats on ≥ 6 of the past 14 days. Visits 0 and 5 have no comparable alcohol measure.

Aim 1b windows from the same woman were not allowed to overlap, so 46 candidate windows that began before the end of an earlier window were excluded. Aim 1a retained overlapping windows (41 in the analytic sample), and each first observed onset was counted in only one event window. Abbreviations: E2, estradiol; FSH, follicle-stimulating hormone; SWAN, Study of Women’s Health Across the Nation; VMS, vasomotor symptoms.

**Table S1.** Association-model adjustment steps and sensitivity analyses.

| Model | Adjustment | Sample | Windows | Women | Events | HR (95% CI) | p |
|---|---|---|---|---|---|---|---|
| **Aim 1a: frequent VMS → first observed at-risk drinking** | | | | | | | |
| *Primary* | | | | | | | |
| Index visit, age, drinks/week, stage, E2, FSH | index visit, age, drinks/week, menopausal stage, ln E2, ln FSH | Primary analytic sample | 11,584 | 2,642 | 169 | 1.70 (1.17–2.47) | 0.005 |
| *Additional adjustment* | | | | | | | |
| Minimal: index visit, age, drinks/week | index visit, age, drinks/week | Primary analytic sample | 11,584 | 2,642 | 169 | 1.66 (1.15–2.39) | 0.006 |
| Minimal + stage | index visit, age, drinks/week, menopausal stage | Primary analytic sample | 11,584 | 2,642 | 169 | 1.69 (1.17–2.44) | 0.005 |
| Minimal + E2, FSH | index visit, age, drinks/week, ln E2, ln FSH | Primary analytic sample | 11,584 | 2,642 | 169 | 1.69 (1.16–2.46) | 0.006 |
| E2 and FSH standardized within visit | index visit, age, drinks/week, menopausal stage, ln E2, ln FSH (ln E2 and ln FSH standardized within visit) | Primary analytic sample | 11,584 | 2,642 | 169 | 1.70 (1.17–2.46) | 0.006 |
| Primary + smoking, BMI, psychotropics | index visit, age, drinks/week, menopausal stage, ln E2, ln FSH, smoking, BMI, psychotropic medication | Complete cases on the added covariates (smaller than the primary sample) | 11,317 | 2,607 | 164 | 1.46 (0.99–2.15) | 0.054 |
| Primary + smoking, BMI, psychotropics, HT | index visit, age, drinks/week, menopausal stage, ln E2, ln FSH, smoking, BMI, psychotropic medication, current hormone therapy | Complete cases on the added covariates (smaller than the primary sample) | 11,317 | 2,607 | 164 | 1.43 (0.96–2.13) | 0.078 |
| *Sensitivity (sample restriction)* | | | | | | | |
| Natural menopause stages only | index visit, age, drinks/week, menopausal stage, ln E2, ln FSH | Natural menopause stages only (surgical and indeterminate stage excluded) | 10,154 | 2,552 | 144 | 1.83 (1.22–2.75) | 0.004 |
| Current HT users excluded | index visit, age, drinks/week, menopausal stage, ln E2, ln FSH | Current hormone therapy users excluded | 10,211 | 2,586 | 145 | 1.67 (1.10–2.54) | 0.017 |
| Quality-flagged E2 values excluded | index visit, age, drinks/week, menopausal stage, ln E2, ln FSH | Quality-flagged E2 values excluded | 11,331 | 2,628 | 165 | 1.67 (1.15–2.43) | 0.007 |
| *Subgroup (stage-specific estimate)* | | | | | | | |
| Pre- or early perimenopause | index visit, age, drinks/week, ln E2, ln FSH, late-stage indicator; exposure × stage group (one model) | Stratum: Pre- or early perimenopause | 6,221 | 2,239 | 101 | 2.24 (1.34–3.74) | 0.002 |
| Late perimenopause or postmenopause | index visit, age, drinks/week, ln E2, ln FSH, late-stage indicator; exposure × stage group (one model) | Stratum: Late perimenopause or postmenopause | 3,933 | 1,522 | 43 | 1.33 (0.70–2.51) | 0.379 |
| *Hot flashes, night sweats and cold sweats separately* | | | | | | | |
| Frequent hot flashes alone | index visit, age, drinks/week, menopausal stage, ln E2, ln FSH | Primary analytic sample (complete cases on the model's covariates) | 11,570 | 2,642 | 169 | 1.66 (1.11–2.48) | 0.014 |
| Frequent night sweats alone | index visit, age, drinks/week, menopausal stage, ln E2, ln FSH | Primary analytic sample (complete cases on the model's covariates) | 11,558 | 2,641 | 169 | 1.81 (1.16–2.81) | 0.009 |
| Frequent cold sweats alone | index visit, age, drinks/week, menopausal stage, ln E2, ln FSH | Primary analytic sample (complete cases on the model's covariates) | 11,546 | 2,641 | 168 | 2.48 (1.16–5.29) | 0.019 |
| *Sensitivity (complete VMS items)* | | | | | | | |
| Frequent VMS, all three VMS items answered | index visit, age, drinks/week, menopausal stage, ln E2, ln FSH | Windows with all three VMS items answered at the index visit | 11,517 | 2,641 | 168 | 1.67 (1.14–2.43) | 0.008 |
| *Sensitivity (observed history)* | | | | | | | |

| Model | Adjustment | Sample | Windows | Women | Events | HR (95% CI) | p |
| --- | --- | --- | --- | --- | --- | --- | --- |
| Alcohol observed at the preceding comparable visit | index visit, age, drinks/week, menopausal stage, ln E2, ln FSH | Windows whose preceding comparable visit (V01 to V10, excluding V05) has an alcohol assessment | 10,829 | 2,567 | 167 | 1.75 (1.20–2.54) | 0.004 |
| Alcohol observed at every earlier comparable visit | index visit, age, drinks/week, menopausal stage, ln E2, ln FSH | Windows with an alcohol assessment at every earlier comparable visit from V01 | 7,919 | 2,127 | 107 | 1.87 (1.18–2.98) | 0.008 |
| *Adjustment ladder, common sample* | | | | | | | |
| Primary specification, common sample | index visit, age, drinks/week, menopausal stage, ln E2, ln FSH | Common sample (complete cases on the fullest model) | 11,317 | 2,607 | 164 | 1.65 (1.12–2.42) | 0.011 |
| + current HT, common sample | index visit, age, drinks/week, menopausal stage, ln E2, ln FSH, current hormone therapy | Common sample (complete cases on the fullest model) | 11,317 | 2,607 | 164 | 1.62 (1.09–2.41) | 0.017 |
| *Hormones as predictors (HR per 1 SD)* | | | | | | | |
| ln E2 | index visit, age, drinks/week, menopausal stage, ln E2, ln FSH, frequent VMS (hormone per 1 SD of its log value) | Primary analytic sample (complete cases on the model's covariates) | 11,584 | 2,642 | 169 | 1.03 (0.84–1.26) | 0.791 |
| ln FSH | index visit, age, drinks/week, menopausal stage, ln E2, ln FSH, frequent VMS (hormone per 1 SD of its log value) | Primary analytic sample (complete cases on the model's covariates) | 11,584 | 2,642 | 169 | 1.00 (0.79–1.25) | 0.969 |
| **Aim 1b: ln(1 + drinks/wk) → first observed frequent VMS** | | | | | | | |
| *Primary* | | | | | | | |
| Index visit, age, stage, E2, FSH | index visit, age, menopausal stage, ln E2, ln FSH | Primary analytic sample | 9,176 | 2,182 | 867 | 1.13 (1.04–1.23) | 0.003 |
| *Additional adjustment* | | | | | | | |
| Minimal: index visit, age | index visit, age | Primary analytic sample | 9,176 | 2,182 | 867 | 1.15 (1.06–1.25) | <0.001 |
| Minimal + stage | index visit, age, menopausal stage | Primary analytic sample | 9,176 | 2,182 | 867 | 1.14 (1.05–1.24) | 0.001 |
| Minimal + E2, FSH | index visit, age, ln E2, ln FSH | Primary analytic sample | 9,176 | 2,182 | 867 | 1.14 (1.05–1.24) | 0.001 |
| E2 and FSH standardized within visit | index visit, age, menopausal stage, ln E2, ln FSH (ln E2 and ln FSH standardized within visit) | Primary analytic sample | 9,176 | 2,182 | 867 | 1.13 (1.04–1.23) | 0.003 |
| Primary + HT | index visit, age, menopausal stage, ln E2, ln FSH, current hormone therapy | Primary analytic sample | 9,176 | 2,182 | 867 | 1.13 (1.04–1.23) | 0.003 |
| Primary + smoking, BMI, psychotropics | index visit, age, menopausal stage, ln E2, ln FSH, smoking, BMI, psychotropic medication | Complete cases on the added covariates (smaller than the primary sample) | 9,004 | 2,162 | 848 | 1.11 (1.02–1.21) | 0.012 |
| Primary + smoking, BMI, psychotropics, HT | index visit, age, menopausal stage, ln E2, ln FSH, smoking, BMI, psychotropic medication, current hormone therapy | Complete cases on the added covariates (smaller than the primary sample) | 9,004 | 2,162 | 848 | 1.11 (1.02–1.21) | 0.012 |
| A4: Primary + smoking, BMI, psychotropics, HT, SES, CES-D | index visit, age, menopausal stage, ln E2, ln FSH, smoking, BMI, psychotropic medication, current hormone therapy, household income, education, CES-D score | Complete cases on the added covariates (smaller than the primary sample) | 8,530 | 2,108 | 810 | 1.14 (1.04–1.24) | 0.004 |
| *Sensitivity (sample restriction)* | | | | | | | |
| Natural menopause stages only | index visit, age, menopausal stage, ln E2, ln FSH | Natural menopause stages only (surgical and indeterminate stage excluded) | 8,145 | 2,088 | 740 | 1.15 (1.06–1.26) | 0.001 |
| Current HT users excluded | index visit, age, menopausal stage, ln E2, ln FSH | Current hormone therapy users excluded | 8,232 | 2,110 | 745 | 1.14 (1.04–1.24) | 0.003 |

| Model | Adjustment | Sample | Windows | Women | Events | HR (95% CI) | p |
| --- | --- | --- | --- | --- | --- | --- | --- |
| Quality-flagged E2 values excluded | index visit, age, menopausal stage, ln E2, ln FSH | Quality-flagged E2 values excluded | 8,967 | 2,169 | 852 | 1.13 (1.04–1.23) | 0.003 |
| *Subgroup (stage-specific estimate)* | | | | | | | |
| Pre- or early perimenopause | index visit, age, ln E2, ln FSH, late-stage indicator; exposure × stage group (one model) | Stratum: Pre- or early perimenopause | 6,045 | 1,934 | 538 | 1.09 (0.99–1.21) | 0.086 |
| Late perimenopause or postmenopause | index visit, age, ln E2, ln FSH, late-stage indicator; exposure × stage group (one model) | Stratum: Late perimenopause or postmenopause | 2,100 | 787 | 202 | 1.33 (1.12–1.58) | 0.001 |
| *Sensitivity (cohort definition)* | | | | | | | |
| V00 VMS history ignored | index visit, age, menopausal stage, ln E2, ln FSH | First observed onset defined without baseline (V00) VMS history | 9,587 | 2,328 | 960 | 1.12 (1.04–1.21) | 0.004 |
| *Sensitivity (complete VMS items)* | | | | | | | |
| All three VMS items answered | index visit, age, menopausal stage, ln E2, ln FSH | First observed onset counting only VMS assessments with all three items answered (index, earlier and follow-up visits) | 9,102 | 2,184 | 864 | 1.13 (1.04–1.23) | 0.003 |
| *Sensitivity (observed history)* | | | | | | | |
| VMS observed at the preceding visit | index visit, age, menopausal stage, ln E2, ln FSH | Windows whose preceding visit has a VMS assessment | 8,948 | 2,128 | 839 | 1.14 (1.05–1.24) | 0.002 |
| VMS observed at every earlier visit | index visit, age, menopausal stage, ln E2, ln FSH | Windows with a VMS assessment at every earlier visit from V00 | 8,568 | 2,025 | 798 | 1.15 (1.05–1.25) | 0.001 |
| *Adjustment ladder, common sample (A4 is shown above)* | | | | | | | |
| A1: Primary covariates | index visit, age, menopausal stage, ln E2, ln FSH | Common sample (complete cases on the fullest model) | 8,530 | 2,108 | 810 | 1.13 (1.04–1.23) | 0.004 |
| A2: A1 + smoking, BMI, psychotropic medication, current HT | index visit, age, menopausal stage, ln E2, ln FSH, smoking, BMI, psychotropic medication, current hormone therapy | Common sample (complete cases on the fullest model) | 8,530 | 2,108 | 810 | 1.11 (1.02–1.21) | 0.016 |
| A3: A2 + household income, education | index visit, age, menopausal stage, ln E2, ln FSH, smoking, BMI, psychotropic medication, current hormone therapy, household income, education | Common sample (complete cases on the fullest model) | 8,530 | 2,108 | 810 | 1.14 (1.04–1.24) | 0.004 |
| A5: A4 + sleep trouble (possible mediator) | index visit, age, menopausal stage, ln E2, ln FSH, smoking, BMI, psychotropic medication, current hormone therapy, household income, education, CES-D score, sleep trouble | Common sample (complete cases on the fullest model) | 8,530 | 2,108 | 810 | 1.14 (1.04–1.24) | 0.004 |
| *Additional adjustment* | | | | | | | |
| + index hot-flash, night-sweat and cold-sweat frequency (sub-threshold) | index visit, age, menopausal stage, ln E2, ln FSH, index hot-flash, night-sweat and cold-sweat frequency | Primary analytic sample (complete cases on the model's covariates) | 9,140 | 2,177 | 865 | 1.13 (1.04–1.23) | 0.003 |
| *Beverage-specific* | | | | | | | |
| Beer, log(drinks/wk + 1) | index visit, age, menopausal stage, ln E2, ln FSH | Primary analytic sample (complete cases on the model's covariates) | 9,176 | 2,182 | 867 | 1.24 (1.08–1.41) | 0.002 |
| Wine, log(drinks/wk + 1) | index visit, age, menopausal stage, ln E2, ln FSH | Primary analytic sample (complete cases on the model's covariates) | 9,176 | 2,182 | 867 | 1.10 (1.00–1.21) | 0.046 |

| Model | Adjustment | Sample | Windows | Women | Events | HR (95% CI) | p |
| --- | --- | --- | --- | --- | --- | --- | --- |
| Liquor, log(drinks/wk + 1) | index visit, age, menopausal stage, ln E2, ln FSH | Primary analytic sample (complete cases on the model's covariates) | 9,176 | 2,182 | 867 | 1.13 (0.94–1.37) | 0.186 |
| *Dose-response, restricted cubic spline (knots at 0.18, 0.98 and 7.12 drinks/week; p for nonlinearity = 0.143)* | | | | | | | |
| 1 vs 0 drinks/week | index visit, age, menopausal stage, ln E2, ln FSH, smoking, BMI, psychotropic medication, current hormone therapy, household income, education, CES-D score, spline term | Common sample (complete cases on the fullest model) | 8,530 | 2,108 | 810 | 0.98 (0.83–1.15) | – |
| 3 vs 0 drinks/week | index visit, age, menopausal stage, ln E2, ln FSH, smoking, BMI, psychotropic medication, current hormone therapy, household income, education, CES-D score, spline term | Common sample (complete cases on the fullest model) | 8,530 | 2,108 | 810 | 1.07 (0.87–1.30) | – |
| 7 vs 0 drinks/week | index visit, age, menopausal stage, ln E2, ln FSH, smoking, BMI, psychotropic medication, current hormone therapy, household income, education, CES-D score, spline term | Common sample (complete cases on the fullest model) | 8,530 | 2,108 | 810 | 1.25 (1.04–1.51) | – |
| 14 vs 0 drinks/week | index visit, age, menopausal stage, ln E2, ln FSH, smoking, BMI, psychotropic medication, current hormone therapy, household income, education, CES-D score, spline term | Common sample (complete cases on the fullest model) | 8,530 | 2,108 | 810 | 1.47 (1.16–1.86) | – |
| *Hormone therapy initiation during follow-up* | | | | | | | |
| No HT at index | index visit, age, menopausal stage, ln E2, ln FSH, smoking, BMI, psychotropic medication, household income, education, CES-D score | Complete cases on the A4 covariates, no current hormone therapy at index | 7,655 | 2,040 | 700 | 1.14 (1.04–1.26) | 0.006 |
| No HT at index, HT initiators excluded | index visit, age, menopausal stage, ln E2, ln FSH, smoking, BMI, psychotropic medication, household income, education, CES-D score | As above, excluding women who started hormone therapy during follow-up | 7,294 | 1,956 | 655 | 1.16 (1.05–1.28) | 0.003 |
| *Inverse-probability-of-follow-up weighting* | | | | | | | |
| A4, weighted (stabilized weights 0.91–1.04) | index visit, age, menopausal stage, ln E2, ln FSH, smoking, BMI, psychotropic medication, current hormone therapy, household income, education, CES-D score | Common sample (complete cases on the fullest model), weighted | 8,530 | 2,108 | 810 | 1.14 (1.04–1.24) | 0.005 |

Estimates are from pooled discrete-time models with a complementary log-log link and standard errors clustered by woman. Aim 1a hazard ratios compare windows with and without frequent VMS at index; Aim 1b hazard ratios are per unit of ln(1 + drinks/week) unless otherwise stated. Hormone estimates are per 1 SD of ln E2 or ln FSH. A1–A5 label the Aim 1b adjustment ladder on a common sample (A4 adds all measured confounders; A5 adds sleep trouble as a possible mediator) and are distinct from the prediction predictor sets B0 and M0–M6. Minimal-adjustment models, models with ln E2 and ln FSH standardized within visit, and, for Aim 1b, a cohort definition that ignores baseline (V00) VMS history are additional checks of the primary specification. Spline contrasts compare the stated consumption with none. Stabilized inverse-probability weights for having a follow-up assessment were estimated from drinks/week, age, index visit, menopausal stage, smoking, BMI and CES-D score and truncated at the 1st and 99th percentiles.

Abbreviations: CI, confidence interval; E2, estradiol; FSH, follicle-stimulating hormone; HR, hazard ratio; HT, hormone therapy; VMS, vasomotor symptoms.

**Table S2.** Prediction performance across cumulative symptom-domain sets.

| Predictor set | Predictors, n | AUROC (95% CI) | AUPRC (95% CI) | Calibration intercept (95% CI) | Calibration slope (95% CI) | Brier score | Log loss | ΔAUROC vs previous set (95% CI) | ΔAUPRC vs previous set (95% CI) |
| --- | --- | --- | --- | --- | --- | --- | --- | --- | --- |
| **Elastic Net** | | | | | | | | | |
| B0: drinks/week, age, household income (+ missing indicator), marital status | 8 | 0.768 (0.733–0.801) | 0.159 (0.129–0.199) | −0.01 (−0.17, 0.14) | 1.18 (1.01–1.37) | 0.0472 | 0.184 | | |
| M0: B0 + VMS history (mean and maximum vasomotor score at earlier visits) | 10 | 0.785 (0.751–0.819) | 0.174 (0.139–0.225) | 0.00 (−0.17, 0.14) | 1.13 (0.96–1.32) | 0.0464 | 0.178 | +0.018 (+0.007, +0.029) | +0.015 (−0.006, +0.042) |
| M1: M0 + mood (irritability, mood changes, feeling blue, tense/nervous) | 14 | 0.781 (0.745–0.815) | 0.165 (0.134–0.211) | −0.01 (−0.17, 0.14) | 1.17 (1.00–1.37) | 0.0467 | 0.180 | −0.004 (−0.009, 0.000) | −0.009 (−0.020, 0.000) |
| M2: M1 + sleep (trouble falling asleep, waking several times, waking early) | 17 | 0.780 (0.743–0.814) | 0.164 (0.133–0.209) | −0.01 (−0.17, 0.14) | 1.17 (0.99–1.36) | 0.0467 | 0.180 | −0.001 (−0.006, +0.003) | −0.001 (−0.013, +0.008) |
| M3: M2 + urogenital (vaginal dryness, urine leakage) | 19 | 0.780 (0.746–0.812) | 0.172 (0.139–0.218) | 0.00 (−0.17, 0.14) | 1.20 (1.02–1.39) | 0.0466 | 0.180 | 0.000 (−0.007, +0.006) | +0.008 (−0.004, +0.022) |
| M4: M3 + musculoskeletal (stiffness, aches/back pain, bodily pain) | 22 | 0.780 (0.746–0.812) | 0.171 (0.137–0.219) | 0.00 (−0.17, 0.15) | 1.19 (1.02–1.38) | 0.0467 | 0.181 | 0.000 (−0.006, +0.006) | −0.001 (−0.010, +0.009) |
| M5: M4 + cognitive (forgetfulness) | 23 | 0.780 (0.747–0.812) | 0.168 (0.133–0.215) | −0.01 (−0.17, 0.14) | 1.22 (1.05–1.42) | 0.0468 | 0.181 | 0.000 (−0.003, +0.004) | −0.003 (−0.013, +0.006) |
| M6: M5 + other somatic (heart racing, headaches, tiredness) | 26 | 0.777 (0.744–0.810) | 0.160 (0.130–0.206) | −0.01 (−0.17, 0.14) | 1.20 (1.02–1.39) | 0.0469 | 0.182 | −0.003 (−0.005, 0.000) | −0.008 (−0.016, 0.000) |
| **XGBoost** | | | | | | | | | |
| B0: drinks/week, age, household income (+ missing indicator), marital status | 8 | 0.761 (0.724–0.795) | 0.146 (0.118–0.183) | −0.22 (−0.38, −0.07) | 1.14 (0.94–1.35) | 0.0473 | 0.185 | | |
| M0: B0 + VMS history (mean and maximum vasomotor score at earlier visits) | 10 | 0.768 (0.732–0.801) | 0.142 (0.118–0.177) | −0.18 (−0.35, −0.03) | 1.09 (0.92–1.28) | 0.0473 | 0.184 | +0.007 (−0.005, +0.019) | −0.003 (−0.017, +0.009) |
| M1: M0 + mood (irritability, mood changes, feeling blue, tense/nervous) | 14 | 0.759 (0.723–0.794) | 0.139 (0.115–0.171) | −0.26 (−0.43, −0.11) | 1.12 (0.93–1.34) | 0.0477 | 0.187 | −0.009 (−0.017, +0.001) | −0.004 (−0.013, +0.005) |
| M2: M1 + sleep (trouble falling asleep, waking several times, waking early) | 17 | 0.765 (0.728–0.800) | 0.144 (0.118–0.178) | −0.16 (−0.33, −0.01) | 1.03 (0.86–1.23) | 0.0474 | 0.184 | +0.005 (−0.006, +0.017) | +0.005 (−0.003, +0.014) |
| M3: M2 + urogenital (vaginal dryness, urine leakage) | 19 | 0.755 (0.717–0.791) | 0.141 (0.116–0.176) | −0.28 (−0.44, −0.13) | 1.07 (0.87–1.29) | 0.0478 | 0.188 | −0.010 (−0.019, +0.001) | −0.003 (−0.011, +0.006) |
| M4: M3 + musculoskeletal (stiffness, aches/back pain, bodily pain) | 22 | 0.748 (0.712–0.782) | 0.137 (0.113–0.172) | −0.29 (−0.45, −0.14) | 1.06 (0.87–1.28) | 0.0480 | 0.189 | −0.007 (−0.019, +0.004) | −0.004 (−0.012, +0.005) |

| Predictor set | Predictors, n | AUROC (95% CI) | AUPRC (95% CI) | Calibration intercept (95% CI) | Calibration slope (95% CI) | Brier score | Log loss | ΔAUROC vs previous set (95% CI) | ΔAUPRC vs previous set (95% CI) |
| --- | --- | --- | --- | --- | --- | --- | --- | --- | --- |
| M5: M4 + cognitive (forgetfulness) | 23 | 0.752 (0.717–0.787) | 0.139 (0.112–0.173) | −0.26 (−0.43, −0.12) | 1.07 (0.89–1.29) | 0.0479 | 0.189 | +0.005 (−0.005, +0.014) | +0.002 (−0.006, +0.009) |
| M6: M5 + other somatic (heart racing, headaches, tiredness) | 26 | 0.764 (0.728–0.799) | 0.138 (0.114–0.170) | −0.20 (−0.37, −0.05) | 1.08 (0.90–1.28) | 0.0476 | 0.185 | +0.012 (+0.002, +0.022) | −0.001 (−0.013, +0.008) |
| **Support vector machine** | | | | | | | | | |
| B0: drinks/week, age, household income (+ missing indicator), marital status | 8 | 0.775 (0.736–0.810) | 0.169 (0.135–0.216) | 0.00 (−0.17, 0.15) | 0.97 (0.81–1.13) | 0.0465 | 0.180 | | |
| M0: B0 + VMS history (mean and maximum vasomotor score at earlier visits) | 10 | 0.786 (0.750–0.820) | 0.174 (0.138–0.227) | 0.01 (−0.16, 0.16) | 0.96 (0.82–1.12) | 0.0463 | 0.178 | +0.011 (+0.003, +0.021) | +0.005 (−0.010, +0.023) |
| M1: M0 + mood (irritability, mood changes, feeling blue, tense/nervous) | 14 | 0.787 (0.750–0.819) | 0.170 (0.135–0.222) | 0.00 (−0.16, 0.16) | 0.97 (0.81–1.12) | 0.0464 | 0.178 | +0.001 (−0.006, +0.007) | −0.004 (−0.017, +0.008) |
| M2: M1 + sleep (trouble falling asleep, waking several times, waking early) | 17 | 0.786 (0.747–0.819) | 0.176 (0.137–0.231) | 0.01 (−0.16, 0.16) | 0.97 (0.82–1.13) | 0.0463 | 0.178 | −0.001 (−0.005, +0.002) | +0.006 (−0.003, +0.017) |
| M3: M2 + urogenital (vaginal dryness, urine leakage) | 19 | 0.790 (0.754–0.821) | 0.174 (0.138–0.226) | 0.01 (−0.16, 0.16) | 0.98 (0.84–1.14) | 0.0463 | 0.177 | +0.004 (−0.002, +0.011) | −0.002 (−0.018, +0.011) |
| M4: M3 + musculoskeletal (stiffness, aches/back pain, bodily pain) | 22 | 0.786 (0.749–0.818) | 0.169 (0.134–0.223) | 0.01 (−0.16, 0.16) | 0.98 (0.83–1.14) | 0.0465 | 0.178 | −0.004 (−0.007, 0.000) | −0.004 (−0.015, +0.006) |
| M5: M4 + cognitive (forgetfulness) | 23 | 0.786 (0.750–0.818) | 0.172 (0.136–0.226) | 0.01 (−0.15, 0.16) | 0.98 (0.83–1.14) | 0.0464 | 0.178 | 0.000 (−0.002, +0.002) | +0.002 (−0.003, +0.008) |
| M6: M5 + other somatic (heart racing, headaches, tiredness) | 26 | 0.785 (0.748–0.818) | 0.173 (0.136–0.224) | 0.01 (−0.16, 0.15) | 0.98 (0.83–1.15) | 0.0464 | 0.178 | −0.001 (−0.005, +0.003) | +0.001 (−0.008, +0.013) |

Each set adds the listed items to the previous set. Metrics are averaged over five repeats of woman-grouped 10-fold cross-validation; percentile 95% CIs are from 1,000 woman-level bootstrap resamples. Δ values are paired differences from the previous set. M1–M6 were exploratory (163 events).

Abbreviations: AUPRC, area under the precision-recall curve; AUROC, area under the receiver operating characteristic curve; CI, confidence interval; VMS, vasomotor symptoms.

**Table S3.** Alcohol response categories and symptom variable definitions.

**A. Beer, wine, and liquor frequency categories**

| Code | Response category | Drinks/week assigned |
| --- | --- | --- |
| 1 | None or < 1/month | 0.06 |
| 2 | 1–3/month | 0.46 |
| 3 | 1/week | 1 |
| 4 | 2–4/week | 3 |
| 5 | 5–6/week | 5.5 |
| 6 | 1/day | 7 |
| 7 | 2–3/day | 17.5 |
| 8 | 4/day | 28 |
| 9 | ≥ 5/day | 35 |

Values were summed across beer, wine, and liquor. Women reporting no drinking since the preceding visit were assigned zero.

**B. Symptom variable definitions**

| Symptom | Definition (index visit) |
| --- | --- |
| Frequent VMS | Hot flashes, night sweats, or cold sweats on ≥ 6 of the past 14 days |
| Mood | Feeling blue, irritability, tense/nervous or mood changes on ≥ 6 of the past 14 days |
| Sleep | Trouble falling asleep, waking several times or waking early ≥ 3 times per week |
| Urogenital | Any vaginal dryness in the past 2 weeks, or any urine leakage |
| Musculoskeletal | Any stiffness or backaches in the past 2 weeks, or moderate or worse bodily pain in the past 4 weeks |
| Cognitive | Any forgetfulness in the past 2 weeks |
| Other somatic | Any heart pounding/racing or headaches in the past 2 weeks, or tired most or all of the time in the past 4 weeks |

Abbreviation: VMS, vasomotor symptoms.

**Table S4.** Associations involving additional symptom domains.

| | | | | Primary adjustment | | | Additionally adjusted for frequent VMS | | |
|---|---|---|---|---|---|---|---|---|---|
| **Domain** | **Windows** | **Women** | **Events** | **HR (95% CI)** | **p** | **q** | **HR (95% CI)** | **p** | **q** |
| **Symptom domain at index → first observed at-risk drinking** | | | | | | | | | |
| Mood | 11,584 | 2,642 | 169 | 1.23 (0.86–1.74) | 0.255 | 0.812 | 1.11 (0.78–1.58) | 0.570 | 0.936 |
| Sleep | 11,526 | 2,641 | 169 | 1.11 (0.82–1.52) | 0.498 | 0.812 | 1.01 (0.73–1.39) | 0.948 | 0.948 |
| Urogenital | 11,582 | 2,643 | 169 | 0.87 (0.63–1.19) | 0.384 | 0.812 | 0.82 (0.59–1.13) | 0.230 | 0.936 |
| Musculoskeletal | 11,590 | 2,643 | 169 | 0.95 (0.63–1.43) | 0.804 | 0.929 | 0.89 (0.59–1.35) | 0.583 | 0.936 |
| Cognitive | 11,565 | 2,641 | 169 | 1.11 (0.80–1.52) | 0.541 | 0.812 | 1.06 (0.77–1.46) | 0.730 | 0.936 |
| Other somatic | 11,590 | 2,643 | 169 | 1.01 (0.73–1.40) | 0.929 | 0.929 | 0.95 (0.69–1.33) | 0.780 | 0.936 |
| **ln(1 + drinks/week) at index → first observed onset of the symptom domain** | | | | | | | | | |
| Mood | 8,268 | 1,852 | 603 | 1.04 (0.94–1.15) | 0.449 | 0.618 | 1.03 (0.93–1.13) | 0.578 | 0.668 |
| Sleep | 5,816 | 1,560 | 733 | 1.09 (1.00–1.18) | 0.041 | 0.247 | 1.08 (0.99–1.17) | 0.074 | 0.446 |
| Urogenital | 2,161 | 661 | 355 | 0.98 (0.86–1.11) | 0.738 | 0.738 | 0.97 (0.86–1.10) | 0.668 | 0.668 |
| Musculoskeletal | 524 | 234 | 179 | 1.09 (0.89–1.33) | 0.405 | 0.618 | 1.10 (0.90–1.34) | 0.364 | 0.668 |
| Cognitive | 2,168 | 682 | 389 | 0.92 (0.81–1.05) | 0.241 | 0.618 | 0.92 (0.81–1.05) | 0.235 | 0.668 |
| Other somatic | 1,267 | 434 | 269 | 0.95 (0.82–1.11) | 0.515 | 0.618 | 0.95 (0.82–1.11) | 0.517 | 0.668 |

Domain definitions are given in Table S3. Primary adjustment follows the primary model for each direction. q values are Benjamini–Hochberg false discovery rate-adjusted p values across the six domains, within each direction and model.

Abbreviations: CI, confidence interval; HR, hazard ratio; VMS, vasomotor symptoms.

**Table S5.** Characteristics of included and excluded index windows.

| | Aim 1a: VMS to at-risk drinking | | Aim 1b: alcohol to VMS | |
|---|---|---|---|---|
| **Characteristic** | **Included** | **Excluded** | **Included** | **Excluded** |
| Eligible index windows, n | 11,584 | 1,063 | 9,176 | 797 |
| Women, n | 2,642 | 680 | 2,182 | 522 |
| Outcome events, n (%) | 169 (1.5) | 10 (0.9) | 867 (9.4) | 85 (10.7) |
| Age, years, mean (SD) | 50.3 (3.9) | 51.0 (3.7) | 49.5 (3.6) | 49.9 (3.4) |
| Drinks/week, median (IQR) | 0.18 (0.00–0.98) | 0.18 (0.00–0.98) | 0.18 (0.00–1.52) | 0.58 (0.00–3.12) |
| Frequent VMS (≥ 6 of the past 14 days), % [n missing] | 20.0 [0] | 24.4 [14] | 0.0 [0] | 0.0 [0] |
| BMI, $kg/m^2$, mean (SD) [n missing] | 28.7 (7.3) [266] | 29.4 (7.2) [406] | 27.7 (7.0) [170] | 28.5 (6.9) [275] |
| CES-D ≥ 16, % [n missing] | 17.7 [76] | 20.3 [62] | 14.1 [46] | 17.2 [42] |
| Psychotropic medication, current, % [n missing] | 15.0 [0] | 18.5 [27] | 11.6 [0] | 13.8 [22] |
| Hormone therapy, current, % [n missing] | 11.9 [0] | 12.0 [27] | 10.3 [0] | 10.6 [22] |
| Menopausal stage [n missing] | [0] | [36] | [0] | [29] |
| Premenopausal, % | 11.0 | 7.6 | 14.5 | 10.3 |
| Early perimenopausal, % | 42.7 | 41.1 | 51.4 | 52.1 |
| Late perimenopausal, % | 8.6 | 8.5 | 6.6 | 7.2 |
| Postmenopausal, % | 25.4 | 30.7 | 16.2 | 17.7 |
| Surgical menopause, % | 4.0 | 5.7 | 2.8 | 4.3 |
| Indeterminate (HT use), % | 8.4 | 6.4 | 8.4 | 8.5 |
| Smoking [n missing] | [1] | [0] | [2] | [0] |
| Never, % | 62.6 | 57.4 | 64.9 | 61.9 |
| Former, % | 25.8 | 27.8 | 24.9 | 22.3 |
| Current, % | 11.5 | 14.9 | 10.3 | 15.8 |
| Education (screener) [n missing] | [61] | [3] | [64] | [5] |
| Less than high school, % | 4.4 | 6.3 | 3.8 | 4.9 |
| High school, % | 16.0 | 17.9 | 13.9 | 18.6 |
| Some college/technical, % | 31.9 | 34.7 | 28.5 | 28.8 |
| College degree, % | 22.5 | 17.4 | 25.5 | 18.6 |
| Postgraduate, % | 25.2 | 23.7 | 28.3 | 29.2 |
| Household income [n missing] | [564] | [66] | [427] | [47] |
| < $20,000, % | 9.4 | 10.3 | 7.4 | 8.7 |
| $20,000–49,999, % | 28.2 | 30.2 | 27.3 | 28.7 |
| $50,000–99,999, % | 32.3 | 29.8 | 35.1 | 34.1 |
| ≥ $100,000, % | 30.2 | 29.7 | 30.3 | 28.5 |
| Marital status [n missing] | [9] | [30] | [4] | [23] |
| Single/never married, % | 12.5 | 12.6 | 13.0 | 14.2 |
| Married/living as married, % | 66.4 | 66.6 | 67.2 | 64.9 |
| Separated, % | 3.2 | 4.5 | 3.1 | 4.0 |
| Widowed, % | 3.2 | 2.7 | 2.5 | 1.7 |

| | **Aim 1a: VMS to at-risk drinking** | | **Aim 1b: alcohol to VMS** | |
| --- | --- | --- | --- | --- |
| **Characteristic** | **Included** | **Excluded** | **Included** | **Excluded** |
| Divorced, % | 14.8 | 13.6 | 14.3 | 15.2 |

Excluded windows met the eligibility criteria for each first observed onset cohort but lacked one or more variables in the primary model, mainly E2 or FSH. Characteristics are measured at the index visit; women may contribute several windows, and a woman can appear in both columns. Numbers in brackets are missing values. The Aim 2 sample used imputation and had no complete-case exclusions.

Abbreviations: BMI, body mass index; CES-D, Center for Epidemiologic Studies Depression Scale; E2, estradiol; FSH, follicle-stimulating hormone; HT, hormone therapy; IQR, interquartile range; VMS, vasomotor symptoms.
